# Hypertension Care and Ischemic Stroke Risk: A Mismatch in Normal-Weight Adults

**DOI:** 10.64898/2026.11.30.26369342

**Authors:** Tian Wei, Qiang Du, Jiaying Zeng, Bingxuan Zheng, Ze-jiaxin Niu, Yi Chen, Puxun Tian

**Affiliations:** Department of Kidney Transplantation, Hospital of Nephropathy, The First Affiliated Hospital of Xi’an Jiaotong University, Xi’an, Shaanxi 710061, China; Division of Gastrointestinal Surgery, Department of General Surgery, West China Hospital of Sichuan University, Chengdu, Sichuan 610041, China; Department of Emergency Medicine, Institute of Disaster Medicine and Institute of Emergency Medicine, West China Hospital, West China School of Medicine, Sichuan University, Chengdu, Sichuan 610041, China; Department of Nuclear Medicine, The Second Affiliated Hospital of Xi’an Jiaotong University, Xi’an, Shaanxi 710004, China

**Keywords:** Normal-weight adults, Body mass index, Unrecognized hypertension, Hypertension care cascade, Ischemic stroke, Competing risk

## Abstract

**Background:** Normal-weight adults have lower hypertension recognition and treatment rates, but their ischemic stroke burden after untreated screen-detected elevated blood pressure (BP) remains unclear. We examined body mass index (BMI) disparities in hypertension care across two Chinese cohorts and ischemic stroke incidence across BMI and care phenotypes in the China Kadoorie Biobank (CKB).

**Methods:** We assessed recognition and recent medication use among 173,774 hypertensive adults in CKB, replicated in 4,207 hypertensive participants from the 2015 China Health and Retirement Longitudinal Study (CHARLS). In 503,837 CKB participants, competing-risk models estimated standardized 5- and 10-year ischemic stroke incidence across BMI and care states, focusing on 102,774 adults with screen-detected elevated BP (≥140/90 mmHg) without prior diagnosis or treatment.

**Results:** In CKB, standardized prior diagnosis and recent medication use were lower in normal-weight (26.12%, 25.27%) than obese adults (40.23%, 41.31%), with all four contrasts replicated in CHARLS. Over a median 11.94 years, 53,197 endpoint records occurred. Among normal-weight adults, 10-year incidence was 8.72% (95% CI, 8.49–8.95) with screen-detected elevated BP versus 5.25% (95% CI, 5.14–5.36) in untreated normotensive peers (difference, 3.47 percentage points; 95% CI, 3.22–3.72), exceeding untreated normotensive adults with overweight (6.34%) or obesity (7.29%). After BP adjustment, 10-year incidence in normal-weight adults was 10.26% (95% CI, 9.99–10.53).

**Conclusions:** Normal-weight adults face pronounced gaps in hypertension recognition and treatment yet carry a substantial 10-year ischemic stroke burden when screening BP is elevated, surpassing that of normotensive adults with obesity. Elevated screening BP warrants confirmation and vascular risk assessment regardless of BMI.

## 1. Introduction

Hypertension remains the leading modifiable risk factor for stroke in China^1,2^. Despite advances in blood pressure screening and pharmacotherapy, substantial gaps in the hypertension care cascade persist^3^. National surveillance data indicated that only 38.3% of Chinese adults aged 18–69 years with hypertension were aware of their condition and 34.6% received treatment in 2018^4^, with more recent national estimates remaining suboptimal at 43.3% and 38.7% in 2021–2022^5^. Identifying patient phenotypes that are systematically overlooked in routine care and quantifying their long-term vascular risk is essential for closing prevention gaps.

Body mass index (BMI) strongly shapes not only hypertension prevalence but also its clinical recognition and management. In the China PEACE Million Persons Project, adults without obesity were significantly less likely to be aware of their hypertension or receive antihypertensive therapy^6^, a pattern corroborated by data from the China Health and Nutrition Survey^7^. In routine clinical encounters, excess adiposity often serves as a visible heuristic cue that prompts opportunistic blood pressure screening and diagnostic vigilance, whereas a normal BMI may inadvertently foster diagnostic inertia and lower perceived cardiovascular risk among both clinicians and patients^8-10^. Although Qiu et al. recently examined BMI-related differences in hypertension care and composite cardiovascular outcomes^11^, the long-term absolute risk of ischemic stroke specifically among normal-weight adults who present with screen-detected elevated blood pressure, yet lack a prior diagnosis or recent treatment, remains poorly defined.

Previous analyses in the China Kadoorie Biobank (CKB) showed that higher BMI increased ischemic stroke risk largely through elevated usual systolic blood pressure^12^, and subsequent CKB models incorporated blood pressure, treatment status, and waist circumference to predict 10-year cardiovascular risk^13^. However, relative risk estimates and general prediction equations do not directly address a pressing clinical question: whether normal-weight adults with screen-detected elevated blood pressure carry a clinically actionable 10-year absolute stroke risk, comparable to or exceeding guideline thresholds for primary prevention^14^, despite lacking obesity-related risk cues. Furthermore, accounting for competing non-stroke mortality is critical for generating realistic, unbiased 10-year absolute risk estimates to guide clinical risk communication and follow-up intensity.

Therefore, we first examined BMI-associated disparities in hypertension recognition and recent antihypertensive medication use in CKB and evaluated the external reproducibility of these care patterns in the 2015 China Health and Retirement Longitudinal Study (CHARLS). Second, within the prospective CKB cohort, we quantified standardized 5- and 10-year cumulative ischemic stroke incidence across joint BMI and baseline hypertension care states while accounting for competing death, focusing on normal-weight adults with screen-detected elevated blood pressure before and after accounting for measured blood pressure severity.

## 2. Methods

### 2.1. Study Design and Data Sources

This study used data from the China Kadoorie Biobank (CKB), a prospective cohort of Chinese adults whose design and follow-up procedures have been described previously^15-17^. We examined associations of body mass index (BMI) and baseline hypertension care status with long-term ischemic stroke risk in CKB, and independently replicated BMI-associated disparities in hypertension recognition and antihypertensive medication use in the 2015 wave of the China Health and Retirement Longitudinal Study (CHARLS)^18^. Long-term stroke outcomes were evaluated exclusively in CKB.

### 2.2. Study Population

In CKB, participants with baseline stroke or transient ischemic attack, missing core exposure data, or non-positive follow-up were excluded. The eligible cohort was used for stroke analyses, whereas hypertension care analyses included participants with elevated blood pressure, prior hypertension diagnosis, or recent antihypertensive medication use. Those with elevated blood pressure without prior diagnosis or recent medication use formed the screen-detected subgroup.

For external replication, CHARLS 2015 participants aged 45–79 years with positive biomarker weights, plausible BMI, valid blood pressure measurements, and hypertension (elevated blood pressure or current Western antihypertensive medication use) were eligible. Cross-cohort comparisons used definition-aligned CKB participants aged 45–79 years meeting elevated blood pressure or recent medication criteria. The primary CHARLS analysis included 4,207 complete-case participants, with outcome-specific available-case sensitivity analyses detailed in Supplementary Figure S1 and Supplementary Methods.

### 2.3. BMI and Hypertension Care Definitions

BMI was calculated from measured weight and height and categorized using Chinese cutoffs: underweight (<18.5 kg/m²), normal weight (18.5–<24.0 kg/m²), overweight (24.0–<28.0 kg/m²), and obesity (≥28.0 kg/m²)^19^. In supplementary central adiposity analyses in CKB, waist-to-height ratio (WHtR) was calculated as waist circumference divided by standing height (abdominal adiposity defined as WHtR ≥0.50), alongside sex-specific thresholds for high waist circumference (≥90 cm for men and ≥85 cm for women)^19^. Elevated blood pressure was defined as systolic blood pressure ≥140 mmHg or diastolic blood pressure ≥90 mmHg^20^. In CKB, baseline self-reported previous hypertension diagnosis and antihypertensive medication use in the preceding 2 days defined six mutually exclusive care states: no previous diagnosis or recent medication use with blood pressure below (C1) or above (C2) the hypertension threshold; previous diagnosis without recent medication use with blood pressure below (C3) or above (C4) the threshold; and recent medication use with controlled (<140/90 mmHg; C5) or uncontrolled (C6) blood pressure, irrespective of previous diagnosis. In CHARLS, blood pressure was averaged from valid readings 2 and 3, and previous physician diagnosis and current Western antihypertensive medication use were ascertained from questionnaire responses (Supplementary Methods).

### 2.4. Outcome Ascertainment and Follow-up

The primary outcome was the first post-baseline record of the CKB-defined ischemic stroke endpoint (CKB0075), comprising ICD-10 codes I63 (cerebral infarction) and I69.3 (sequelae of cerebral infarction). Outcomes were ascertained through linkage to disease and death registries and health insurance records, supplemented by active follow-up^21^. Participants were followed from baseline until the first qualifying endpoint record, death, loss to follow-up, or 31 December 2018, whichever occurred first. Death before a qualifying endpoint record was treated as a competing event, and standardized cumulative incidence was estimated at 5 and 10 years. Stroke outcomes were not assessed in CHARLS.

### 2.5. Statistical Analysis

In CKB, previous hypertension diagnosis and recent antihypertensive medication use were examined using logistic regression among participants with study-defined hypertension. The primary model adjusted for age (four-degree-of-freedom natural cubic spline), sex, region, education, household income, and health insurance. Additional models incorporated diabetes and coronary heart disease, followed by smoking, alcohol consumption, and physical activity. Standardized probabilities were obtained by assigning each BMI category to all participants in turn and averaging predicted probabilities across the empirical analysis sample. Absolute differences relative to normal weight were estimated with 95% confidence intervals (CIs) using the delta method and HC0 robust covariance. Secondary care outcomes included recent medication use among previously diagnosed participants and blood pressure control among recent medication users. In CHARLS, survey-weighted logistic regression accounted for biomarker weights and community clustering, adjusting for age, sex, residence, education, and health insurance, and standardized contrasts were compared descriptively with age- and definition-aligned CKB estimates.

For stroke prognosis, separate cause-specific Cox models for the stroke endpoint and competing death were fitted over 0–<5, 5–<10, and ≥10 years, with baseline hazards stratified by region. Models adjusted for age, sex, education, household income, health insurance, diabetes, coronary heart disease, smoking, alcohol consumption, and physical activity. Age and physical activity were modeled using four-degree-of-freedom natural cubic splines. Cause-specific hazards were combined to estimate standardized 5- and 10-year cumulative incidence while accounting for competing death^22^. Joint BMI–care-state risks were standardized to the full eligible CKB cohort. Within the screen-detected subgroup, models without continuous blood pressure terms were compared with models additionally adjusting for systolic and diastolic blood pressure using four-degree-of-freedom natural cubic splines, with both models standardized to the same subgroup.

Analyses used complete data without imputation. Outcome-specific available-case analyses assessed the robustness of the CHARLS findings. Additional analyses examined central adiposity, alternative exposure definitions, and model specifications. All analyses were conducted using R version 4.4.3. Further statistical details are provided in the Supplementary Methods.

### 2.6. Ethical Approval

The CKB study was approved by the Ethical Review Committee of the Chinese Center for Disease Control and Prevention (005/2004) and the Oxford Tropical Research Ethics Committee (025-04). CHARLS was approved by the Biomedical Ethics Review Committee of Peking University (IRB00001052-11015). Written informed consent was obtained from all participants in both studies.

## 3. Results

### 3.1. Study Population and Baseline Characteristics

Among 512,724 CKB participants, 8,887 were excluded, leaving 503,837 participants in the eligible cohort (mean age, 51.9 years [SD, 10.6]; 59.3% women; Supplementary Figure S1). Overall, 173,774 participants met the study-defined hypertension criteria, including 102,774 with screen-detected elevated blood pressure without prior diagnosis or recent medication use; notably, normal-weight adults accounted for 45.1% (46,369 of 102,774) of this untreated subgroup (Table 1). Over a median follow-up of 11.94 years, 53,197 first post-baseline qualifying endpoint records were identified. The CHARLS replication included 4,207 complete-case hypertensive participants (Supplementary Figure S1), and baseline characteristics of both cohorts are summarized in Table 1.

**Table 1.** Baseline characteristics of the CKB cohort and the CHARLS analysis sample.

|  | **CKB** |  |  |  |  | **CHARLS** |
| **Characteristic** | **Overall** | **Underweight** | **Normal weight** | **Overweight** | **Obesity** | **Overall** |
|---|---|---|---|---|---|---|
| Age (years), mean (SD) | 51.9 (10.6) | 55.6 (12.1) | 51.4 (10.8) | 51.9 (10.2) | 52.4 (10.2) | 63.1 (8.1) |
| Women, n (%) | 298,545 (59.3) | 12,822 (57.9) | 151,185 (57.6) | 99,729 (59.9) | 34,809 (65.8) | 2,195 (52.2) |
| BMI (CHARLS), kg/m<sup>2</sup>, mean (SD) | — | — | — | — | — | 25.0 (3.8) |
| Urban study regions (CKB), n (%) | 220,921 (43.8) | 6,765 (30.6) | 100,267 (38.2) | 84,017 (50.5) | 29,872 (56.5) | — |
| Urban residence (CHARLS), n (%) | — | — | — | — | — | 1,598 (38.0) |
| **Education (CKB), n (%)** |  |  |  |  |  |  |
| No formal schooling | 93,660 (18.6) | 5,903 (26.7) | 49,741 (19.0) | 28,464 (17.1) | 9,552 (18.1) | — |
| Primary or middle school | 304,684 (60.5) | 13,140 (59.4) | 160,679 (61.3) | 99,273 (59.6) | 31,592 (59.7) | — |
| High school or higher | 105,493 (20.9) | 3,087 (13.9) | 51,913 (19.8) | 38,762 (23.3) | 11,731 (22.2) | — |
| **Education (CHARLS), n (%)** |  |  |  |  |  |  |
| Below primary school | — | — | — | — | — | 1,921 (45.7) |
| Primary school | — | — | — | — | — | 1,007 (23.9) |
| Middle school | — | — | — | — | — | 850 (20.2) |
| High school or higher | — | — | — | — | — | 429 (10.2) |
| **Household income, yuan, n (%)** |  |  |  |  |  |  |
| <10,000 | 142,096 (28.2) | 8,429 (38.1) | 80,181 (30.6) | 40,800 (24.5) | 12,686 (24.0) | — |
| 10,000–34,999 | 270,698 (53.7) | 10,868 (49.1) | 137,793 (52.5) | 92,103 (55.3) | 29,934 (56.6) | — |
| ≥35,000 | 91,043 (18.1) | 2,833 (12.8) | 44,359 (16.9) | 33,596 (20.2) | 10,255 (19.4) | — |
| Health insurance, n (%) | 413,746 (82.1) | 16,855 (76.2) | 211,967 (80.8) | 140,083 (84.1) | 44,841 (84.8) | 3,919 (93.2) |
| Current regular smoking, n (%) | 133,224 (26.4) | 7,246 (32.7) | 77,102 (29.4) | 38,784 (23.3) | 10,092 (19.1) | — |
| Weekly alcohol use, n (%) | 75,173 (14.9) | 2,573 (11.6) | 39,219 (15.0) | 25,845 (15.5) | 7,536 (14.3) | — |
| Physical activity (MET-h/day), median (IQR) | 17.7 (10.6 to 30.2) | 16.2 (8.9 to 28.1) | 19.3 (11.2 to 31.8) | 16.8 (10.2 to 29.3) | 14.5 (8.9 to 25.7) | — |
| Diabetes, n (%) | 28,762 (5.7) | 716 (3.2) | 10,524 (4.0) | 11,930 (7.2) | 5,592 (10.6) | — |
| Coronary heart disease, n (%) | 14,245 (2.8) | 444 (2.0) | 5,092 (1.9) | 5,834 (3.5) | 2,875 (5.4) | — |
| SBP (mmHg), mean (SD) | 130.8 (21.1) | 123.8 (21.2) | 127.5 (20.4) | 134.0 (20.8) | 140.3 (21.3) | 143.3 (19.1) |
| DBP (mmHg), mean (SD) | 77.7 (11.1) | 73.1 (10.8) | 75.8 (10.6) | 79.7 (10.9) | 82.7 (11.3) | 82.9 (12.2) |
| **Baseline hypertension care states, n (%)** |  |  |  |  |  |  |
| C1 | 330,063 (65.5) | 17,146 (77.5) | 191,609 (73.0) | 98,035 (58.9) | 23,273 (44.0) | — |
| C2 | 102,774 (20.4) | 3,643 (16.5) | 46,369 (17.7) | 38,270 (23.0) | 14,492 (27.4) | — |
| C3 | 3,613 (0.7) | 90 (0.4) | 1,487 (0.6) | 1,443 (0.9) | 593 (1.1) | — |
| C4 | 13,077 (2.6) | 320 (1.4) | 4,895 (1.9) | 5,342 (3.2) | 2,520 (4.8) | — |
| C5 | 17,080 (3.4) | 314 (1.4) | 5,916 (2.3) | 7,512 (4.5) | 3,338 (6.3) | — |
| C6 | 37,230 (7.4) | 617 (2.8) | 12,057 (4.6) | 15,897 (9.5) | 8,659 (16.4) | — |
| **BMI distribution (CHARLS), n (%)** |  |  |  |  |  |  |
| Underweight | — | — | — | — | — | 145 (3.4) |
| Normal weight | — | — | — | — | — | 1,577 (37.5) |
| Overweight | — | — | — | — | — | 1,650 (39.2) |
| Obesity | — | — | — | — | — | 835 (19.8) |

Values are presented as n (%), mean (SD), or median (IQR). BMI categories were defined using Chinese cutoffs: underweight (<18.5 kg/m<sup>2</sup>), normal weight (18.5–<24.0 kg/m<sup>2</sup>), overweight (24.0–<28.0 kg/m<sup>2</sup>), and obesity (≥28.0 kg/m<sup>2</sup>). Elevated blood pressure was defined as SBP ≥140 mmHg or DBP ≥90 mmHg, and recent antihypertensive medication use referred to the preceding 2 days. C1–C6 denote mutually exclusive baseline hypertension care states: C1, no previous diagnosis or recent medication use with non-elevated blood pressure; C2, no previous diagnosis or recent medication use with elevated blood pressure; C3, previous diagnosis without recent medication use and non-elevated blood pressure; C4, previous diagnosis without recent medication use and elevated blood pressure; C5, recent medication use with controlled blood pressure (<140/90 mmHg); and C6, recent medication use with uncontrolled blood pressure. CHARLS characteristics are unweighted and based on 4,207 participants with complete data. BMI, body mass index; CKB, China Kadoorie Biobank; CHARLS, China Health and Retirement Longitudinal Study; DBP, diastolic blood pressure; IQR, interquartile range; MET-h, metabolic equivalent of task hours; SBP, systolic blood pressure; SD, standard deviation. — indicates a characteristic not reported or not applicable in that cohort; C1–C6 were not classified in CHARLS. Education categories and urban measures retain their cohort-specific definitions and are presented separately.

### 3.2. BMI-Associated Hypertension Care Gradients in CKB

Among 173,774 participants with study-defined hypertension, the standardized probability of previous hypertension diagnosis was lower in those with normal weight (26.12%) than in those who were overweight (34.09%; difference, 7.98 percentage points [95% CI, 7.50–8.45]) or had obesity (40.23%; difference, 14.11 percentage points [95% CI, 13.45–14.77]) (Table 2). A similar gradient was observed for recent antihypertensive medication use (25.27% in normal weight vs. 34.23% in overweight and 41.31% in obesity), with corresponding differences of 8.97 percentage points (95% CI, 8.49–9.44) and 16.04 percentage points (95% CI, 15.39–16.69), respectively. These gradients persisted after further adjustment for comorbidities and lifestyle factors. Conversely, among the 54,310 recent antihypertensive medication users, standardized blood pressure control was lower in participants with overweight (31.30%; difference, −3.15 percentage points [95% CI, −4.07 to −2.24]) or obesity (26.84%; difference, −7.62 percentage points [95% CI, −8.69 to −6.54]) than in those with normal weight (34.45%) (Table 2).

**Table 2.** BMI-associated hypertension care in CKB and CHARLS.

| **Cohort** | **Outcome** | **BMI category** | **N** | **Standardized probability, % (95% CI)** | **Difference vs normal weight, pp (95% CI)** |
|---|---|---|---|---|---|
| **CKB** | Previous diagnosis | Underweight | 4,984 | 18.16 (17.14–19.18) | −7.96 (−9.02 to −6.90) |
|  |  | Normal weight | 70,724 | 26.12 (25.80–26.44) | Reference |
|  |  | Overweight | 68,464 | 34.09 (33.75–34.44) | 7.98 (7.50–8.45) |
|  |  | Obesity | 29,602 | 40.23 (39.67–40.79) | 14.11 (13.45–14.77) |
|  | Recent medication use | Underweight | 4,984 | 16.97 (15.98–17.96) | −8.30 (−9.33 to −7.26) |
|  |  | Normal weight | 70,724 | 25.27 (24.95–25.58) | Reference |
|  |  | Overweight | 68,464 | 34.23 (33.89–34.57) | 8.97 (8.49–9.44) |
|  |  | Obesity | 29,602 | 41.31 (40.76–41.86) | 16.04 (15.39–16.69) |
|  | BP control among recent users | Underweight | 931 | 40.75 (37.50–44.00) | 6.30 (2.98–9.61) |
|  |  | Normal weight | 17,973 | 34.45 (33.75–35.16) | Reference |
|  |  | Overweight | 23,409 | 31.30 (30.72–31.88) | −3.15 (−4.07 to −2.24) |
|  |  | Obesity | 11,997 | 26.84 (26.05–27.63) | −7.62 (−8.69 to −6.54) |
| **CHARLS** | Hypertension recognition | Underweight | 145 | 53.30 (45.12–61.49) | −11.88 (−20.66 to −3.11) |
|  |  | Normal weight | 1,577 | 65.19 (61.73–68.65) | Reference |
|  |  | Overweight | 1,650 | 76.44 (73.35–79.52) | 11.25 (6.43 to 16.07) |
|  |  | Obesity | 835 | 82.77 (79.65–85.88) | 17.58 (13.34 to 21.82) |
|  | Current Western antihypertensive medication use | Underweight | 145 | 45.04 (36.69–53.40) | −8.82 (−17.94 to 0.29) |
|  |  | Normal weight | 1,577 | 53.87 (48.91–58.83) | Reference |
|  |  | Overweight | 1,650 | 68.15 (64.50–71.79) | 14.28 (7.26 to 21.30) |
|  |  | Obesity | 835 | 77.03 (73.47–80.59) | 23.16 (17.02 to 29.30) |

Values are standardized probabilities or absolute differences relative to normal weight, with 95% CIs. Previous diagnosis and recent medication use were assessed among participants with study-defined hypertension. BP control was assessed among recent antihypertensive medication users and defined as SBP <140 mmHg and DBP <90 mmHg. Recent medication use in CKB refers to the preceding 2 days. Models A–D are provided in Data 1. CHARLS estimates were standardized to its shared complete-case hypertension sample. BMI, body mass index; BP, blood pressure; SBP, systolic blood pressure; DBP, diastolic blood pressure; CI, confidence interval; pp, percentage points. CHARLS absolute differences use the same primary shared complete-case sample; underweight contrasts were exploratory.

### 3.3. External Replication of BMI-Associated Care Gradients in CHARLS

In CHARLS 2015, both hypertension recognition and current antihypertensive medication use increased across BMI categories. Compared with normal weight, overweight and obesity were associated with higher recognition probabilities by 11.25 (95% CI, 6.43–16.07) and 17.58 (95% CI, 13.34–21.82) percentage points, respectively, and higher medication-use probabilities by 14.28 (95% CI, 7.26–21.30) and 23.16 (95% CI, 17.02–29.30) percentage points, respectively. All four contrasts were directionally consistent with age-aligned CKB estimates (Figure 1C and Supplementary Figure S4), supporting external replication of the BMI-associated care gradients. In exploratory definition-aligned comparisons, underweight participants had lower point estimates for both care outcomes than normal-weight participants in both cohorts, with a 95% confidence interval that included zero for medication use in CHARLS (Figure 1C).

**Figure 1.**
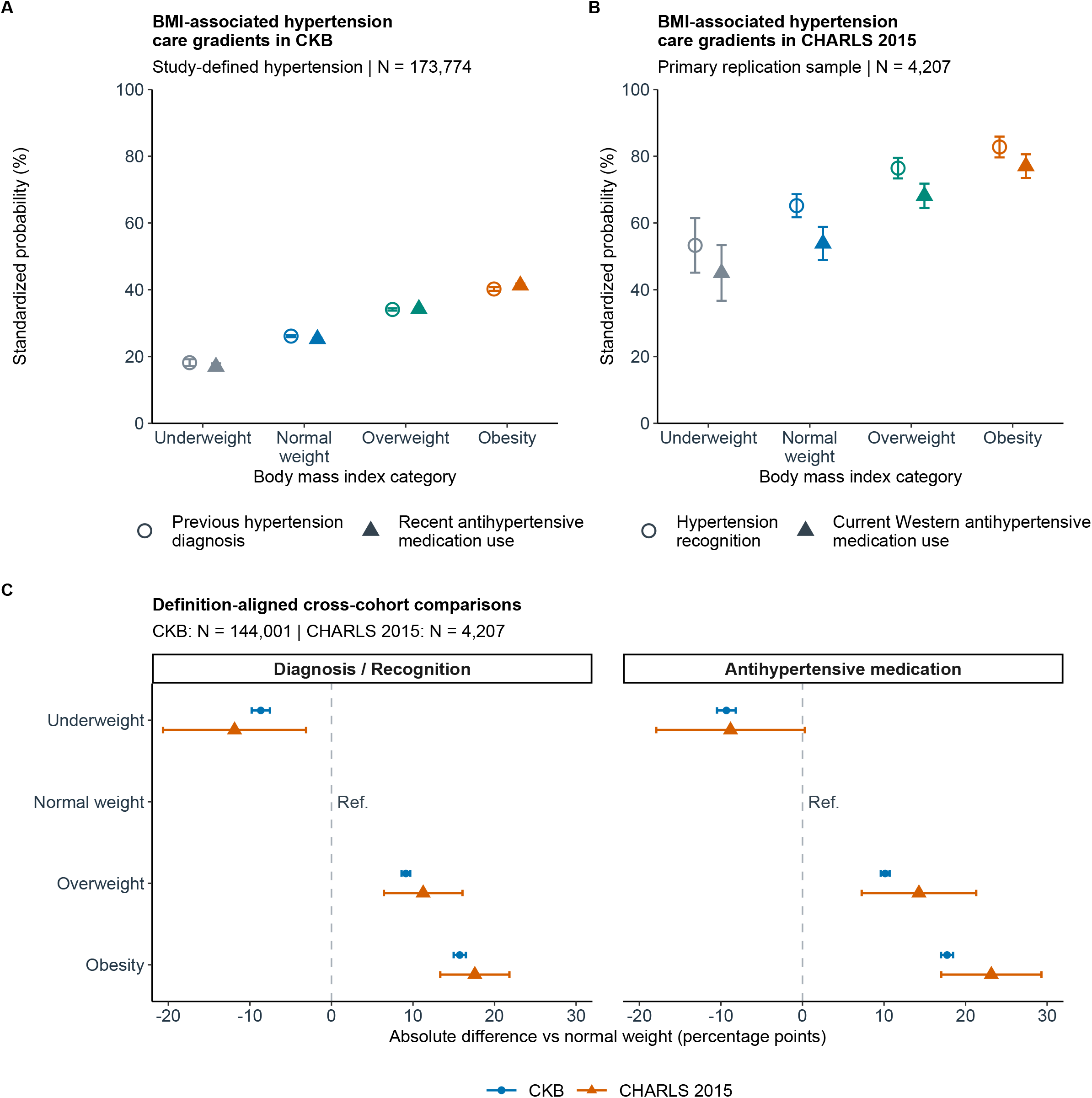
BMI-associated gradients in hypertension care in CKB and CHARLS. (A) Standardized probabilities of previous hypertension diagnosis and recent antihypertensive medication use in CKB. (B) Standardized probabilities of hypertension recognition and current Western antihypertensive medication use in CHARLS 2015. (C) Absolute differences in standardized probabilities relative to normal weight in the definition-aligned CKB and CHARLS samples. Underweight comparisons in panel C were exploratory; CHARLS included 145 underweight participants, and the medication-use confidence interval included zero. Points represent estimates and error bars indicate 95% confidence intervals. Medication use in CKB refers to the preceding 2 days. Estimates in panel C were standardized to the respective cohort populations. BMI, body mass index; CKB, China Kadoorie Biobank; CHARLS, China Health and Retirement Longitudinal Study.

### 3.4. Long-Term Ischemic Stroke Risk Across BMI and Baseline Care States

In the CKB cohort, standardized 10-year cumulative incidence of ischemic stroke varied substantially across BMI categories and baseline hypertension care states (Figure 2). Among participants with normal weight, the 10-year cumulative incidence reached 8.72% in those with screen-detected elevated blood pressure but no previous diagnosis or recent medication use, compared with 5.25% in normotensive, untreated peers, yielding an absolute risk difference of 3.47 percentage points (95% CI, 3.22–3.72). Furthermore, the 8.72% 10-year risk in normal-weight adults with screen-detected elevated blood pressure exceeded the corresponding risks in normotensive, untreated adults with overweight (6.34%; difference, 2.38 percentage points [95% CI, 2.11–2.66]) or obesity (7.29%; difference, 1.42 percentage points [95% CI, 1.02–1.82]) (Figure 2 and Table 3). An additional comparison against normotensive, untreated underweight adults (4.59%) yielded a 10-year risk difference of 4.13 percentage points (95% CI, 3.76–4.51).

**Figure 2.**
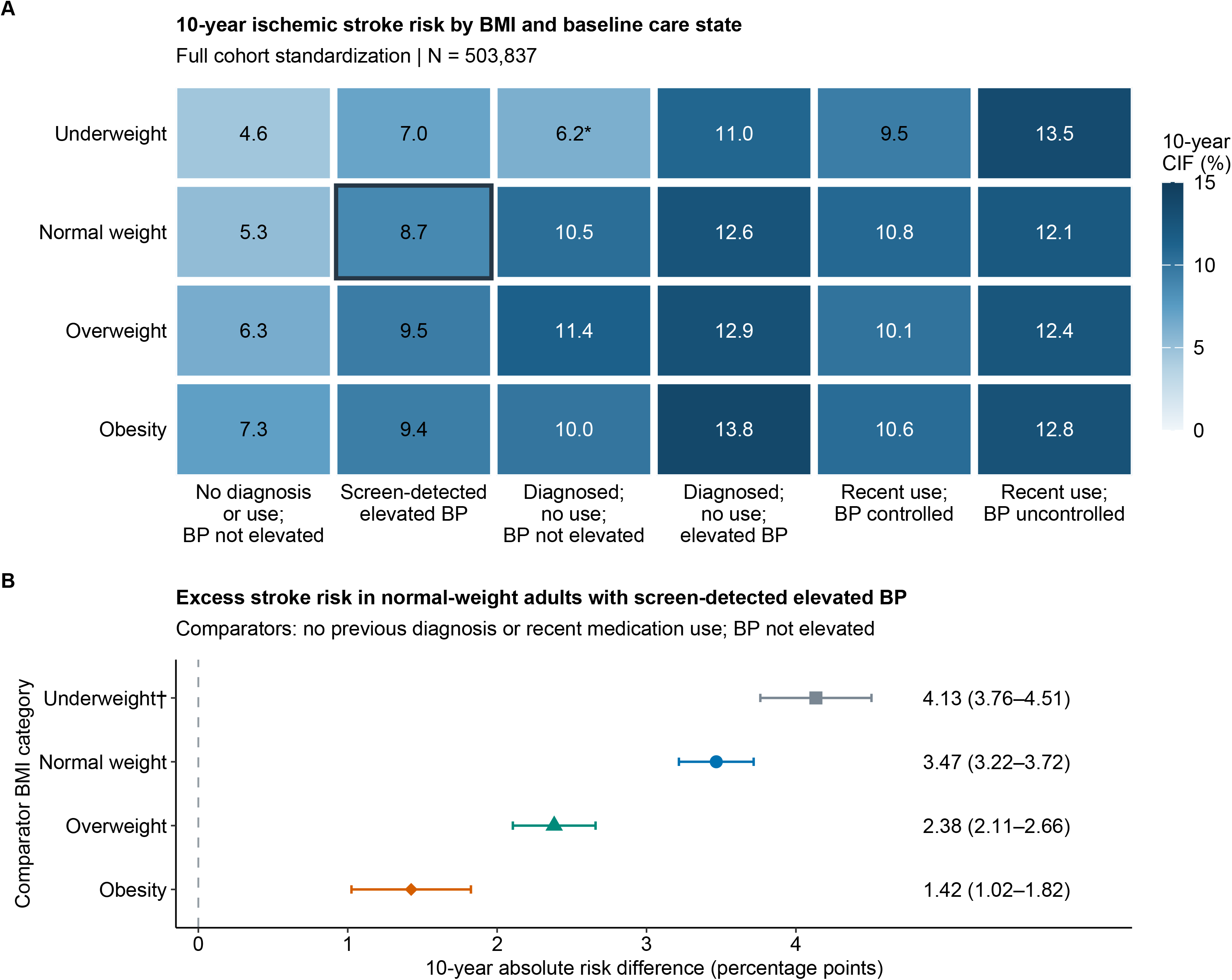
Long-term ischemic stroke risk according to BMI and baseline hypertension care state in CKB. (A) Standardized 10-year cumulative incidence of ischemic stroke across joint BMI and hypertension care states. The outlined cell identifies normal-weight participants with screen-detected elevated BP. (B) Absolute differences in 10-year stroke risk between normal-weight participants with screen-detected elevated BP and participants in each BMI category with non-elevated BP, no previous hypertension diagnosis and no recent antihypertensive medication use. All estimates were standardized to the full CKB cohort, accounting for death as a competing event. Error bars indicate 95% confidence intervals. * Fewer than 20 observed stroke events. BMI, body mass index; BP, blood pressure; CIF, cumulative incidence function; pp, percentage points.

**Table 3.** Standardized absolute differences in ischemic stroke risk by BMI and baseline hypertension care state.

| **Comparison** | **5-year difference, pp (95% CI)** | **10-year difference, pp (95% CI)** |
|---|---|---|
| **Joint BMI and baseline care-state comparisons** |  |  |
| Normal weight: C2 vs C1 | 1.44 (1.28 to 1.59) | 3.47 (3.22 to 3.72) |
| Underweight C2 vs normal weight C2 | −0.58 (−1.01 to −0.14) | −1.77 (−2.49 to −1.05) |
| Overweight C2 vs normal weight C2 | 0.35 (0.14 to 0.56) | 0.81 (0.47 to 1.14) |
| Obesity C2 vs normal weight C2 | 0.38 (0.08 to 0.67) | 0.70 (0.24 to 1.16) |
| Normal weight C2 vs overweight C1 | 1.08 (0.91 to 1.25) | 2.38 (2.11 to 2.66) |
| Normal weight C2 vs obesity C1 | 0.79 (0.55 to 1.03) | 1.42 (1.02 to 1.82) |
| Normal weight C2 vs underweight C1† | 1.63 (1.41 to 1.85) | 4.13 (3.76 to 4.51) |
| **BMI comparisons among participants with screen-detected elevated BP** |  |  |
| Underweight vs normal weight | −0.57 (−1.13 to −0.02) | −1.89 (−2.76 to −1.02) |
| Overweight vs normal weight | 0.26 (0.00 to 0.52) | 0.81 (0.41 to 1.22) |
| Obesity vs normal weight | 0.20 (−0.16 to 0.55) | 0.55 (−0.01 to 1.11) |

Risk differences are expressed in percentage points as the risk in the first group minus that in the comparator group, accounting for death as a competing event. Joint BMI and care-state comparisons were standardized to the full CKB cohort. BP severity-adjusted comparisons were standardized to the screen-detected elevated-BP population, with additional adjustment for measured SBP and DBP. C1, no previous hypertension diagnosis or recent medication use and non-elevated BP; C2, screen-detected elevated BP without previous diagnosis or recent medication use. BMI, body mass index; BP, blood pressure; SBP, systolic blood pressure; DBP, diastolic blood pressure; CI, confidence interval; pp, percentage points. † Additional exploratory comparison.

### 3.5. Stroke Risk After Adjustment for Blood Pressure Severity

Among the 102,774 participants with screen-detected elevated blood pressure but no previous diagnosis or recent antihypertensive medication use, the standardized 10-year cumulative incidence of ischemic stroke after additional adjustment for continuous systolic and diastolic blood pressure was 10.26% in those with normal weight, 11.07% in those who were overweight, and 10.81% in those with obesity (Figure 3(A)). Compared with normal weight, the absolute 10-year risk differences were modest, at 0.81 percentage points (95% CI, 0.41–1.22) for overweight and 0.55 percentage points (95% CI, −0.01 to 1.11) for obesity (Table 3; Figure 3(B)). Within this screen-positive population, these between-BMI risk differences were attenuated compared with models without blood pressure severity adjustment, demonstrating that once screening blood pressure is elevated, normal-weight adults experience a long-term stroke risk approaching that of their overweight and obese counterparts. Sensitivity analyses of the three prespecified 10-year risk contrasts are presented in Supplementary Figure S3.

**Figure 3.**
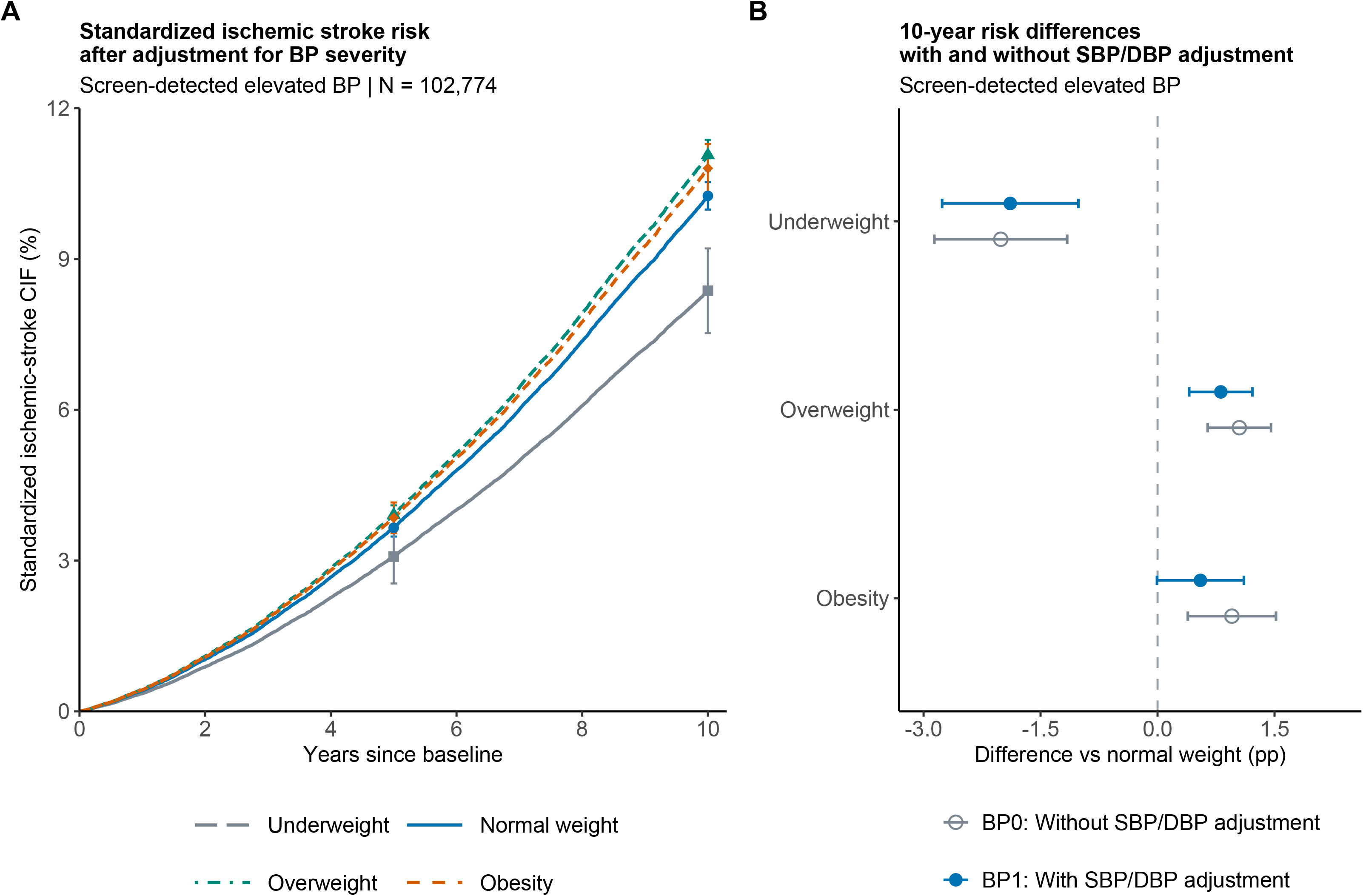
Ischemic stroke risk across BMI categories after accounting for blood pressure severity. (A) Standardized cumulative incidence of ischemic stroke by BMI category among participants with screen-detected elevated BP, with additional adjustment for measured SBP and DBP. (B) Absolute differences in 10-year stroke risk relative to normal weight, before (BP0) and after (BP1) additional adjustment for SBP and DBP. BP0 included covariate adjustment; BP1 additionally adjusted for measured SBP and DBP. Both models were standardized to the same screen-detected population (N = 102,774), accounting for death as a competing event. Error bars indicate 95% confidence intervals. BMI, body mass index; BP, blood pressure; SBP, systolic blood pressure; DBP, diastolic blood pressure; CIF, cumulative incidence function; pp, percentage points.

## 4. Discussion

Across two large, independent Chinese cohorts, normal-weight adults with hypertension had substantially lower probabilities of prior diagnosis and recent antihypertensive treatment than their overweight or obese counterparts. Yet within the prospective CKB cohort, normal-weight adults presenting with screen-detected elevated blood pressure and no prior diagnosis or treatment experienced a high 10-year cumulative incidence of ischemic stroke. Notably, this absolute stroke risk surpassed that observed among normotensive, untreated adults with overweight or obesity, and remained clinically substantial even after accounting for continuous blood pressure severity. Taken together, these findings reveal a critical clinical disconnect: the lower intensity of hypertension recognition and management among lean adults does not reflect lower long-term vascular risk, underscoring that a normal BMI should never be interpreted as protection against hypertension-related stroke.

The positive gradient between BMI and hypertension care aligns with prior Chinese population studies, including the China PEACE Million Persons Project and the China Health and Nutrition Survey^6,7^, and extends the prognostic observations of Qiu et al.^11^ by isolating long-term ischemic stroke incidence across joint BMI and care phenotypes. While institutional capacity^23^ and area-level socioeconomic disparities^24^ contribute to the overall hypertension care cascade in China, the persistence of BMI gradients after comprehensive adjustment for sociodemographic factors, comorbidities, and lifestyle behaviors points toward clinical and behavioral mechanisms. In everyday practice, excess body weight often acts as a salient visual cue that triggers opportunistic blood pressure measurement, formal diagnostic confirmation, and patient adherence. Conversely, lean body habitus may induce diagnostic inertia among clinicians and foster an illusion of metabolic health among patients, resulting in isolated elevated readings being dismissed as transient white-coat or situational fluctuations^9,10,25^. Interestingly, among participants receiving recent antihypertensive medication, standardized blood pressure control was lower in those with obesity (26.84%) than in normal-weight users (34.45%). This divergence suggests that while obesity prompts earlier clinical recognition and treatment initiation, achieving sustained blood pressure control in patients with obesity remains clinically challenging, whereas normal-weight individuals face their primary barrier at the initial steps of diagnosis and treatment initiation.

Quantifying competing-risk-adjusted absolute incidence^22^ underscores the clinical urgency of these missed opportunities. Among normal-weight adults, screen-detected elevated blood pressure conferred a standardized 10-year ischemic stroke risk of 8.72%, representing an absolute excess of 3.47 percentage points (95% CI, 3.22–3.72) over normotensive, untreated normal-weight peers (5.25%). More strikingly from a clinical risk-stratification standpoint, normal-weight adults with unrecognized elevated blood pressure carried a higher 10-year stroke burden than normotensive, untreated adults with overweight (6.34%) or obesity (7.29%) (Table 3; Figure 2). Although this comparison reflects differences in baseline blood pressure rather than an intrinsic hazard of leanness at matched blood pressure levels, it directly challenges the common clinical assumption that normal weight confers low vascular risk. In the context of cardiovascular primary prevention guidelines, a 10-year ischemic stroke incidence approaching 9%, even before accounting for coronary or hemorrhagic events, places these individuals squarely within a high-risk stratum warranting structured clinical intervention^14,26^.

Furthermore, our analyses within the screen-detected population clarify the roles of blood pressure severity and fat distribution. A pooled analysis of Asia-Pacific cohorts found that stroke risk increased with systolic blood pressure across BMI categories^27^, while a large Japanese cohort reported variation in cardiovascular risk across joint BMI and blood pressure strata^28^. Building on these observations, additional adjustment for continuous systolic and diastolic blood pressure in our screen-detected population yielded standardized 10-year stroke incidences of 10.26% in normal weight, 11.07% in overweight, and 10.81% in obesity (Table 3; Figure 3). The modest absolute differences relative to normal weight (0.81 percentage points for overweight and 0.55 percentage points for obesity) suggest that once screening blood pressure is elevated, blood pressure severity itself accounts for the bulk of stroke risk, whereas general adiposity adds limited incremental risk. Beyond general adiposity, however, normal BMI masks substantial heterogeneity in visceral fat distribution (Supplementary Figure S2). Notably, one in four (25.33%) normal-weight participants exhibited abdominal adiposity defined by a waist-to-height ratio (WHtR) ≥0.50, and this normal-weight central obesity phenotype carried an additional 1.34 percentage points (95% CI, 0.78–1.89) in 10-year stroke risk. Consistent with evidence linking normal-weight central obesity to excess cardiovascular mortality^29^, measuring WHtR alongside blood pressure offers clinicians a simple, zero-cost bedside tool to further stratify risk among lean patients.

These findings carry direct, actionable implications for primary care, health check-up centers, and community screening programs. Nearly half (45.1%, or 46,369 individuals) of all CKB participants with unrecognized, screen-detected elevated blood pressure had a normal BMI. Failing to follow up abnormal readings in this large group leaves a major preventable stroke burden unaddressed. Because a single screening elevation does not confirm sustained hypertension, current Chinese and international guidelines recommend timely diagnostic verification via repeat standardized office visits, home blood pressure monitoring (HBPM), or 24-hour ambulatory blood pressure monitoring (ABPM)^20,26,30^. Randomized trial evidence further suggests that the cardiovascular benefits of blood pressure lowering are not materially modified by baseline BMI, reinforcing the importance of appropriate blood pressure management across body-size categories^31^. To overcome weight-related diagnostic inertia in clinical workflows, automated electronic health record prompts and standardized post-screening recall pathways should trigger confirmatory ABPM or HBPM alongside global cardiovascular risk evaluation, including simple waist-to-height ratio assessment, for every patient with elevated screening blood pressure regardless of body size.

Key strengths of this study include the integration of a half-million-person prospective cohort with over a decade of adjudicated follow-up, competing-risk modeling to generate clinically interpretable 10-year absolute stroke risks^22^, and independent external replication of BMI-related care gradients in a nationally representative cohort. Several limitations should also be noted. First, prior hypertension diagnosis and recent antihypertensive medication use were self-reported, with CKB capturing medication intake over the preceding 2 days rather than longitudinal adherence, and baseline blood pressure was assessed at a single visit without repeated longitudinal measurements. Second, direct measures of clinician decision-making, healthcare utilization, and patient risk perception were unavailable, precluding definitive attribution of the care gradients to specific behavioral mechanisms. Third, the CHARLS replication relied on complete-case analysis and differed from CKB in survey period and medication recall windows, and stroke outcomes were evaluated solely in CKB. Fourth, although supplementary analyses explored central adiposity, the independent contribution of body fat distribution within the normal-BMI range remains uncertain, particularly given the lack of additional adjustment for within-category BMI variation. Finally, the CKB ischemic stroke endpoint included both acute cerebral infarction (ICD-10 I63) and sequelae of cerebral infarction (ICD-10 I69.3); therefore, the first qualifying record may not always reflect the exact onset of an acute stroke event. Accordingly, our findings should be interpreted as prognostic differences across baseline clinical phenotypes rather than causal effects of hypertension recognition or treatment.

## 5. Perspectives

Normal-weight adults experience substantial gaps in hypertension recognition and treatment across Chinese populations, yet those with screen-detected elevated blood pressure face a high 10-year risk of ischemic stroke that rivals or exceeds that of higher-BMI phenotypes. Clinicians and public health screening programs must look beyond body habitus: a normal BMI should never delay confirmatory blood pressure monitoring, central adiposity assessment, or timely cardiovascular risk reduction.

## Declaration of AI-Assisted Tools

Generative AI tools were used to assist with manuscript drafting and language editing. All scientific content, statistical results, references, and figures were reviewed and verified by the authors, who take full responsibility for the final manuscript.

## Acknowledgments

The most important acknowledgment is to the participants in the study and the members of the survey teams in each of the 10 regional centers, as well as to the project development and management teams based at Beijing, Oxford, and the 10 regional centers.

## Data source

This research has been conducted using the China Kadoorie Biobank (CKB) resource (www.ckbiobank.org, Request No. DAR-2025-00476). Publication of results does not require or imply approval by the membership of the CKB Collaborative Group.

## Author Contributions

Study conception and design: Tian Wei, Qiang Du, Jiaying Zeng, Yi Chen, and Puxun Tian. Data curation and validation: Tian Wei, Qiang Du, and Bingxuan Zheng. Statistical analysis and visualization: Tian Wei and Qiang Du. Manuscript drafting: Tian Wei, Qiang Du, and Jiaying Zeng. Critical revision: Bingxuan Zheng, Ze-jiaxin Niu, Yi Chen, and Puxun Tian. Funding acquisition: Puxun Tian. Supervision: Ze-jiaxin Niu, Yi Chen, and Puxun Tian. All authors interpreted the data and approved the final manuscript.

## Novelty and Relevance

### What Is New?

Across two Chinese cohorts (CKB and CHARLS), normal-weight adults had substantially lower hypertension recognition and medication use than adults with obesity.

Normal-weight adults with unrecognized, screen-detected high blood pressure faced an 8.72% 10-year ischemic stroke risk, exceeding that of normotensive adults with obesity (7.29%).

### What Is Relevant?

Normal-weight adults accounted for 45.1% of all individuals with unrecognized, screen-detected elevated blood pressure, revealing a substantial mismatch between BMI-associated care patterns and long-term stroke risk.

### Clinical/Pathophysiological Implications?

Normal body weight should not lower clinical vigilance; elevated screening blood pressure warrants prompt confirmatory monitoring, waist-to-height ratio screening, and timely prevention.

